# A Multimuscle Surface EMG Study Relating Perceived Fatigue and Clinician-Rated Muscle Tightness During Isometric Contraction

**DOI:** 10.64898/2026.12.09.26368929

**Authors:** Jihoon Lim, Lei Lu, Kusal Goonewardena, Jefferson Zhe Liu, Ying Tan

## Abstract

Muscle fatigue lacks a universally accepted assessment standard; while commonly used approaches, such as self-report or clinician palpation, are subjective and episodic for continuous monitoring. Surface electromyography (sEMG) provides objective, real-time information but remains underutilized due to poor interpretability, leaving a gap between sensor-derived measures and clinical practice. To address this, we collected high-quality sEMG signals from nine upper-limb muscles in 40 participants performing an isometric task, with fatigue evaluated by both clinicians and participants. First, by comparing post-task top-three fatigue rankings from subjects (SF) and clinicians (CF), we showed using a rank-based test that these rankings differed significantly, demonstrating inconsistency between subjective and clinical perspectives and supporting ranking as a practical means of identifying fatigued versus non-fatigued muscles. Building on this, we identified key sEMG features associated with the two types of fatigue assessment, and trained eight machine learning classifiers to discriminate between fatigued and non-fatigued states. The best area under the receiver operating characteristic curve (AUC-ROC) was 0.878 for CF assessment and 0.753 for SF assessment. We further performed regression analysis to examine associations between sEMG features and CF assessment scores, with the most accurate prediction yielded a mean absolute error (MAE) of 0.107 on the anterior deltoid muscle. These results characterize engineered sEMG features corresponding to perceived fatigue and palpation-based tightness. The study provides a quantitative basis for examining complementary information provided by perception, palpation and electrophysiology on muscle fatigue assessment.

## I Introduction

MUSCLE fatigue is a common, nonspecific symptom associated with many health conditions, often described as overwhelming tiredness, lack of energy, and exhaustion [1]. It is typically linked to difficulties in performing voluntary tasks [2]. If left unaddressed, accumulated fatigue can lead to overwork, chronic fatigue syndromes, overtraining, and serious health complications, including endocrine disorders, immune dysfunction, and organic disease [3], [4]. Therefore, effective monitoring of muscle fatigue is crucial for timely interventions to mitigate these adverse conditions.

Research has identified both physiological changes and subjective experiences as central to fatigue [5]. However, no universally accepted “gold standard” exists for assessing fatigue [6]. This gap persists due to the multifaceted nature of fatigue, which encompasses physiological, psychological, and sociological dimensions, making standardized assessment challenging. Commonly used assessment methods of muscle fatigue generally fall into two categories. The first is self-reported fatigue, typically captured with questionnaires and rating scales that describe perceived exertion and its effect on function and daily activities [7]. For example, the ratings of perceived exertion (RPE) and the Borg CR-10 scale are widely used tools to quantify exertion in specific muscle regions [8]– [11]. The second is clinician-assessed muscle tightness, often performed by palpation, where muscle stiffness and tension are used as proxies for fatigue or overuse [12].

Muscle fatigue can build during sustained activity and subside during recovery. The rate at which fatigue develops and subsides can vary across muscles and tasks [3]. An assessment at a single time point captures only one stage of this process. When collected at discrete time points, such as during clinic visits, self-reports and clinician assessments provide snapshots that may miss changes in muscle status between assessments. Before a physiological signal-derived estimate is used to support a decision, its relationship with those assessments needs to be understood. The present study examines that correspondence rather than evaluating an intervention or its clinical benefit.

Continuous monitoring enables earlier detection of physiological change and supports responsive care [13]. Wearable surface electromyography (sEMG) sensors can continuously and non-invasively record physiological signals [14], [15]. By detecting muscle action potentials, the sEMG sensor provides continuous, real-time information on neuromuscular responses that conventional clinical assessments cannot capture. Thus, continuous sEMG signal monitoring has the potential for capturing muscle dynamics and obtaining comprehensive data on activation patterns [16].

Previous studies have examined fatigue-related changes in sEMG amplitude and spectral content and classified fatigue states using machine learning [17], [18]. Associations between sEMG and perceived exertion have also been investigated [19]. However, the agreement between muscle-specific self-reported fatigue and palpation-based tightness assessments, and the extent to which sEMG features predict each assessment, remain insufficiently characterized.

Our earlier dataset report described the collection of these assessments alongside sEMG during a common isometric protocol [20]. Building on that work, we examined three questions in a sustained isometric upper-limb task. First, to what extent do participants’ self-reported perceived fatigue selections overlap with clinicians’ palpation-based tightness selections, and do their selection distributions across the monitored muscles differ after a sustained isometric upper-limb task? Second, how well can engineered sEMG features predict inclusion in each assessment when subjective assessments are evaluated with the same participant partition? Third, how closely can sEMG features be associated with repeated clinician-rated muscle tightness on the numeric scale, and what do the resulting prediction errors allow us to infer about that relationship? Our comprehensive analysis of perception, palpation and sEMG signals on muscle fatigue assessment provides the context for interpreting these questions.

To the best of our knowledge, this is the first time that the two types of assessment approaches have been evaluated along with sEMG signals in the participants. This dataset provides a robust framework for analyzing the complementary roles of perception, palpation, and electrophysiology in muscle-fatigue assessment. It provides a foundation for examining how perception, palpation and electrophysiology contribute complementary information to muscle-fatigue assessment.

## II. Methods

### A. Experimental Setup and Protocol

Participants were healthy adult men aged 20–45 years with no history of neurological or musculoskeletal disorders, and no upper-limb, shoulder, or neck injury or pain in the preceding 12 months. Additionally, prior to the experiment, all subjects were instructed to disclose any medical conditions or medications to the sports physiotherapist. To minimize the impact of prior physical activities, participants were advised not to exercise or engage in heavy lifting for at least three hours before starting the session. Participants were instructed to perform proper warm-up exercises to reduce the risk of injury, then each participant performed a sustained isometric holding task. The participant was asked to stand with the dominant shoulder flexed to 90° with the elbow extended and the forearm pronated, holding a 1-kg hexagonal dumbbell still for 210 s, following the protocol of our previous study [20]. The study was approved by the Human Research Ethics Committee of The University of Melbourne (ID #1954575), and all participants gave written informed consent in accordance with the Declaration of Helsinki.

The experiments were conducted over two separate periods. The first, performed between August and December 2022, involved 30 participants evaluated by one clinician. To reduce dependence on a single clinician, a second period was conducted, involving 10 additional participants evaluated by a different clinician, between May and June 2025. Cohort-level demographic characteristics are summarised in Supplementary Table S1.

In each period, an experienced clinician identified nine key muscle locations on the upper limb and body for this study. These muscles were selected based on their essential roles in the required actions of sustained isometric contractions. The nine monitored muscles are listed in Fig. 1A. The sensor placement procedure is described below.

**Fig. 1.**
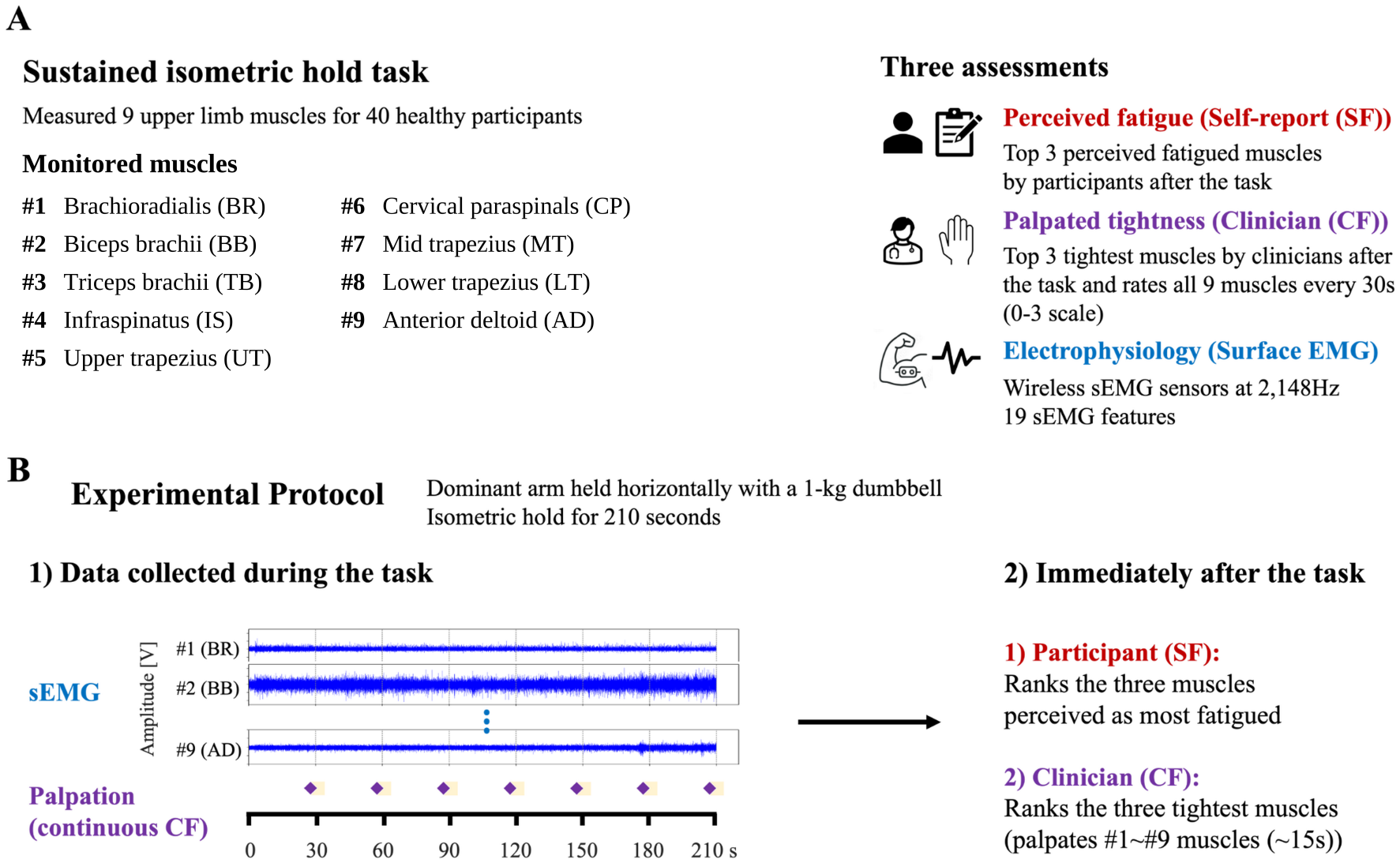
Experimental setup and protocol. A: Sustained isometric holding task, monitored muscles and three assessments; B: Experimental protocol and data collected during the task and immediately after the task.

The arm muscles included the brachioradialis (#1 (BR)), biceps brachii (#2 (BB)), and triceps brachii (#3 (TB)), which are fundamental for elbow flexion and extension and are crucial for lifting and holding objects [21]. The shoulder muscles comprise the deltoid and trapezius muscles (#7 (MT), #8 (LT), #9 (AD)). The deltoid muscle is vital for various shoulder movements, including abduction, flexion, and extension [22], while the trapezius muscles assist in scapular elevation and rotation, contributing to shoulder and neck movement [23]. The neck muscles include the infraspinatus (#4 (IS)), a rotator cuff muscle that stabilizes the glenohumeral joint, which facilitates external rotation and supports balanced shoulder movement [24]. The upper trapezius (#5 (UT)) stabilizes and mobilizes the shoulder girdle and neck. Lastly, the cervical paraspinal muscle (#6 (CP)) stabilizes and mobilizes the spine and is crucial for significant spinal movements, making it the action muscle of the back [25].

Sensors were strategically placed over the muscle belly, between the innervation zone and the distal tendon, with the electrode bars aligned parallel to the muscle fibers, following guidelines and SENIAM recommendations from the literature [26], [27]. Before sensor placement, the skin was shaved where necessary, lightly abraded, and cleaned with alcohol. Sites were located by palpating anatomical landmarks during a brief resisted contraction, and all sensors were placed by the clinician. The isometric contraction task used here minimizes the relative movement between the electrode and skin, which otherwise alters the recorded signal independently of muscle activity and can introduce motion artifacts [28].

The data collection protocol is shown in Fig. 1B.

### B. Data Collection and Processing

#### 1) Subjective Measurements

At each scheduled assessment, the clinician applied pressure over the body surface to evaluate the mechanical state of the underlying tissue, including muscle tone and stiffness [29], and rated its tightness on a four-point scale: 0 (not tight), 1 (slightly tight), 2 (moderately tight), and 3 (tight). The clinician palpated and assessed the nine muscles in a fixed order, from muscles 1 to 9. Each round of assessments took approximately 15 s. Assessments were scheduled at 30 s intervals from 30 s to 210 s, yielding seven ratings per muscle (see Fig. 1B). This technique allows the clinician to localize tight structures and judge the severity of muscle state [30]. In practice, myofascial trigger points and related findings are commonly used as proxies for overuse or fatigue [31]. This continuous measure provides time-resolved information aligned with clinical decision-making, while the top-three lists capture the immediate sense of which muscles require attention.

Immediately after the task, each participant ranked the three muscles that felt most fatigued (*SF assessment*). The clinician palpated all nine muscles in a fixed order, from muscles 1 to 9, and ranked the three tightest muscles (*CF assessment*). The post-task palpation took approximately 15 s.

When a single task engages multiple muscles, assigning a specific numerical score to every muscle is often impractical and burdensome for participants. It also accommodates the difficulty participants often face in distinguishing among multiple adjacent muscles on a numeric scale, particularly posterior ones. In such scenarios, ranking the most affected muscles is a practical alternative that mirrors practical and clinical triage, in which attention is directed first to the muscles of greatest concern [32]. In real clinical contexts, detailed scoring across many muscles is often not feasible, which highlights the value of prioritizing specified muscles rather than scoring every site exhaustively [33].

In such scenarios, ranking by the ordinal scale system of muscles provides a more appropriate and actionable assessment [34]. Therefore, immediately after the 210 s task, each participant identified the three muscles that they perceived as the most fatigued *SF assessment*. This method provided subjective feedback on the participants’ perceived levels of muscle fatigue, based on their personal experiences and observations. Concurrently, the clinician manually palpated the nine muscles and ranked the three tightest muscles *CF assessment*. It represented relative muscle tightness judged by the clinician, rather than a direct physiological measurement of fatigue.

To determine whether participants and the clinician prioritized the same muscles, we compared the distributions of selected muscles between the self-reported fatigue and clinician-assessed tightness using a multinomial framework and Pearson’s chi-square tests of homogeneity.

Let *G* = 40 denote the number of participants with both post-task lists, and let *M* = 9 denote the number of monitored muscles, indexed by *m* = 1, …, *M* as in Fig. 1. Let *A* =*{*SF, CF*}* denote the two types of fatigue assessments. For each participant, each assessment assigns one muscle to the rank *r* ∈ *{*1, 2, 3*}*. 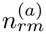 denote the number of participants for whom assessment *a* placed muscle *m* at rank *r*. Thus,

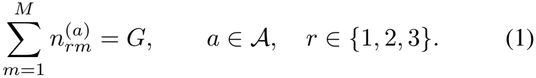

Let 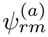 denote the probability that assessment *a* places muscle *m* at rank *r*. For each rank, the null hypothesis of equal marginal selection probabilities is

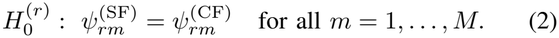

where 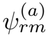 is the probability that muscle *m* is placed at rank *r* in assessment *a*.

Let *M*_*r*_ be the set of muscles selected at rank *r* by at least one assessment. Because both assessments contribute *G* observations at each rank, the expected count for muscle *m* in either assessment under the pooled distribution is 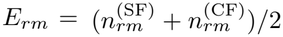. We summarised the discrepancy between the two rank-specific distributions using

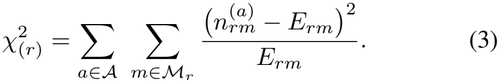

To control the error across the three rank-wise tests, we applied a Bonferroni adjustment. Additionally, the aggregated top-three selections were compared with the same statistic as a separate test.

#### 2) Objective Measurement

Based on our previous pipelines [15], sEMG was recorded with a Delsys Trigno Avanti system from nine muscles selected by the clinician for their roles in the sustained isometric contraction posture: the BR, BB and TB, which flex and extend the elbow [21]; the AD, the prime mover of shoulder flexion [22]; the IS, a rotator cuff muscle that stabilizes the glenohumeral joint [24]; the upper, mid, and lower trapezius (UT, MT and LT), which elevate, retract, and rotate the scapula [23]; and the CP, which stabilize the cervical spine [25].

Raw sEMG was sampled at 2,148 Hz and filtered using a fourth-order Butterworth band-pass filter with cut-off frequencies of 20 and 450 Hz and a second-order Butterworth band-stop filter with cut-off frequencies of 49 and 51 Hz to remove the power frequency noise [35]. Both filters were applied in the forward and reverse directions to avoid phase distortion. Rectification and envelope extraction were performed separately to obtain an amplitude representation of the signal. Neither the rectified signal nor the envelope was used for the spectral analysis (see Fig. 2A).

**Fig. 2.**
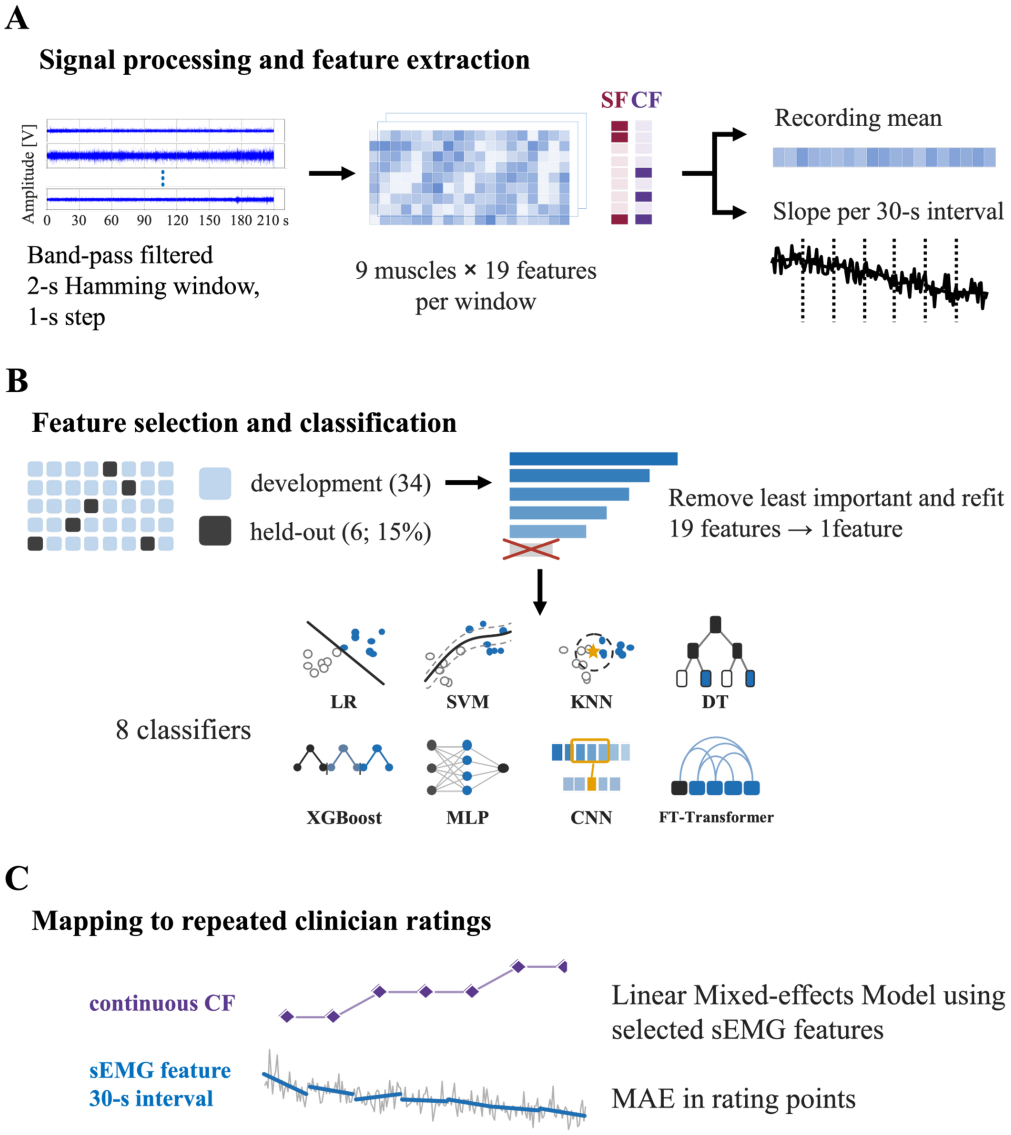
Modeling and statistical analysis. A: signal processing and feature extraction; B: feature selection and classification; C: mapping to repeated clinician ratings.

Then, widely used fatigue-related sEMG features from the literature [16], [18], related to amplitude, wavelength, and frequency are calculated and extracted for post-processing. Common time-domain features include root mean square (RMS; *f01*), mean absolute value (MAV; *f02*), zero crossings (ZCR; *f03*), waveform length (WL; *f04*), integrated EMG (IEMG; *f05*), standard deviation (STD; *f06*), mean absolute deviation (MAD; *f07*), root mean square successive difference (RMSSC; *f08*), variance (VAR; *f09*), number of peaks (NOP; *f10*), and number of zero crossings (NZC; *f11*). Meanwhile, frequency-domain features are calculated as median frequency (MDF; *f12*), mean frequency (MNF; *f13*), spectral entropy (SE; *f14*), skewness of the power spectrum (SKEW; *f15*), kurtosis of the power spectrum (KURT; *f16*), total power (TP; *f17*), delta band power (DBP; *f18*), and peak frequency (PF; *f19*).

The sEMG features were computed using filtered, unrectified signals in 2 s Hamming windows with 50% overlap. The frequency-domain features were calculated from the resulting fast Fourier transform (FFT) based power spectra. The window values were aggregated differently in the following two tasks. For classification, the window values of each feature were averaged across the full 210 s recording, producing one vector per participant–muscle recording. For the repeated-rating analysis, we aggregated features within each 30 s interval ending at a scheduled rating time. A least-squares fitted slope was estimated for each descriptor in each interval. The seven interval slopes were standardized within the corresponding recording and paired with its seven scheduled ratings.

During sustained isometric contractions, fatigue-related changes in sEMG can include increases in amplitude measures such as RMS and MAV, and a shift in spectral power towards lower frequencies. This shift can be reflected in a decrease in MDF or MNF [16], [18]. The direction and magnitude of these changes depend on the contraction conditions and muscle activation and may vary across muscles and participants. Fig. 2A illustrates how we estimated the slope of each feature within each 30 s interval. The sign of the fitted slope indicates whether the feature increased or decreased, and its magnitude indicates the estimated rate of change over that interval.

Each participant performed a single trial, so the variability was examined across participants and muscles. To quantify between-participant variability, we calculated the coefficient of variation for each sEMG feature separately for each muscle. We repeated the calculation after dividing each value by the same participant’s mean for that feature across the nine muscles. Then, we summarised the between-participant, muscle-specific coefficient of variation using their median across nine muscles.

### C. Modeling and Statistical Analysis

We developed and validated two complementary modeling approaches to construct a link from sEMG features to subjective assessments: (i) machine learning classifiers that discriminate fatigued from non-fatigued states using selected sEMG features, and (ii) a linear mixed-effects model (LMM) and an Elastic Net model that predict the clinician’s continuous palpation-based score over time.

#### 1) Participant-level development and evaluation

Each participant was assessed by one clinician. We therefore compared post-task muscle selections between the two groups of participants. For each muscle, we used Fisher’s exact test to compare the proportion of participants for whom the muscle was selected in the top three, with Holm adjustment across the nine muscles. A permutation test assessed the overall difference in selection profiles between the groups, while Spearman’s rank correlation summarised the similarity in the ranking of muscles by selection proportion.

Before classification model development, we randomly assigned six of the 40 participants (15%) to a held-out test set. The remaining 34 participants formed the development cohort. Only data from the development cohort were used to fit scaling parameters, rank and select features, tune hyperparameters, and train the models. The six held-out participants were excluded from feature selection, scaling, hyperparameter tuning, and model fitting, so the unseen participants did not influence feature selection.

For the repeated 0–3 muscle-tightness ratings, we included clinician as a fixed effect in the linear mixed-effects models to allow for a difference in average ratings between the groups. Each clinician assessed a different cohort in a different collection period, so the clinician term represents a group difference that may also reflect cohort and collection-period effects.

#### 2) Feature selection and classification

Feature selection was performed separately for SF and CF assessments. First, a Random Forest (RF) classifier [36] was used to provide outcome-specific feature importance scores. Then, Recursive Feature Elimination (RFE) [37] was applied to generate a full ordering of features together with performance traces along the elimination path. The process began with all 19 features, and a class-weighted RF was fitted. The RFE removed the least important feature and refit the RF on the remaining features until one feature remained, allowing systematic evaluation of model performance. The ranking was always computed from training participants only, within each outer development fold for the internal estimates, and from all development participants for the final models.

Using the sEMG features, a binary classification model was trained and evaluated to classify fatigued and nonfatigued muscle classes. For each assessment, inclusion in the participant-specific post-task top-three list was denoted
as 1 and non-inclusion as 0. These labels indicated relative top-three inclusion within each participant’s assessment rather than an independently verified physiological fatigue state. To mitigate class imbalance, we incorporated balanced class weighting into the training procedure [38].

We compared eight classifiers for predicting whether a muscle was included in the top-three selections for each assessment. The classifiers were logistic regression (LR), support vector machine (SVM), *k*-nearest neighbours (KNN), decision tree (DT), convolutional neural networks (CNN), XGBoost, multilayer perceptron (MLP), and the Feature Tokenizer Transformer (FT-Transformer) [39]. Supplementary Table S2 summarises the model inputs and the hyperparameters considered during model development.

These models provide complementary approaches to prediction from engineered features, including linear, kernel-based, distance-based, tree-based, fully connected, convolutional, and attention-based representations. The comparison examines whether the choice of different models changes the ability to reproduce the assessment-specific muscle selections.

We included the CNN as one of several candidate classifiers to evaluate how well a convolutional architecture could predict assessment-specific muscle selections from engineered sEMG features. The CNN was included as a candidate nonlinear mapping from the engineered features to the assessment-derived binary outcome. The CNN is described in more detail for two reasons. Convolutional networks are a deep architecture often applied to complex physiological signals [38]. Here, due to limited samples of participants, each classifier receives a vector of engineered features rather than the raw sEMG signal, and models were developed for tabular data. The convolution computation depends on how that vector is arranged, and the architecture itself was selected during development. The convolution does not learn temporal fatigue templates or recurrent dependencies, and because neighboring positions are adjacent in rank rather than in physiology, its local receptive fields carry no anatomical or spectral meaning. Therefore, the CNN was included as a weight-sharing nonlinear mapping of the engineered features.

We trained separate models for self-reported fatigue and clinician-assessed muscle tightness, using the features retained by RF–RFE for each outcome. For each participant–muscle observation, the CNN received a one-channel vector containing the recording mean of each of the *k* retained features. In each cross-validation fold, the features were standardized using statistics computed from the training participants in that fold. The one-dimensional convolution operates across the feature dimension, and the CNN was not used to learn temporal fatigue templates or recurrent dependencies.

The architecture search considered one to three convolutional blocks, 8–64 filters, and dense layers with 16–256 units. The convolutional layers were followed by ReLU activation, batch normalisation, and pooling along the feature dimension. The resulting feature maps were flattened and passed through fully connected layers. During training, dropout randomly set a proportion of activations to zero. A single sigmoid output estimated the probability that the muscle appeared in the corresponding post-task top-three list.

We tuned each classifier’s hyperparameters using nested, participant-grouped cross-validation within the development cohort. Within each outer training fold, hyperparameters were tuned in the inner folds. All muscle recordings from a given participant were kept together at both levels. To reduce the risk of overfitting, we limited the CNN architectures to at most three convolutional blocks and applied dropout, which randomly set a proportion of activations to zero during training. Balanced class weighting was used during training. After nested cross-validation, we selected the final hyperparameters using participant-grouped cross-validation on all 34 development participants. We then refitted each selected pipeline on the full development cohort and evaluated it once on the six held-out participants, whose data were excluded from all stages of model development.

The model performance was first evaluated using the area under the receiver operating characteristic curve (AUC-ROC) [40]. Higher AUC-ROC values indicate better model performance in discriminating between the two classes. AUC-ROC curves plot the true-positive rate against the false-positive rate. We also computed the average precision (AP), the area under the precision–recall curve, which focuses on the muscles included in the top three.

#### 3) Mapping of sEMG Features to Clinically Meaningful Fatigue Measure

The classification analysis used post-task muscle selection. For the repeated and continuous CF analysis, we examined how changes in sEMG features related to clinician ratings of muscle tightness during the task. Ratings were collected from 40 participants, comprising 30 assessed by clinician 1 and 10 by clinician 2. The protocol scheduled seven ratings on a 0-3 scale for each nine muscles at 30-s intervals (see Fig. 1B). The model fitting was performed using the selected sEMG features, which were mapped to the clinician’s continuous assessment.

Let **X** ∈ ℝ^*N×k*^ be the matrix of selected sEMG features after standardization for *N* paired observations and *k* retained features. Its *i*th row is 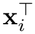, where **x**_*i*_ = (*x*_*i*1_, …, *x*_*ik*_)^⊤^ ∈ ℝ^*k*^ and *x*_*ij*_ is the standardised sEMG feature value *j* for observation *i*. The corresponding ratings are collected in **y** = (*y*_1_, …, *y*_*N*_)^⊤^ ∈ *{*0, 1, 2, 3*}*^*N*^.

We fitted an Elastic Net regression, treating the four ordered ratings as numerical scores. The predicted score for observation *i* is

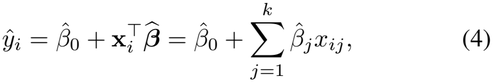

where 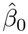 is the estimated intercept and 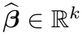 is the vector of estimated feature coefficients. We estimated these coefficients by minimising

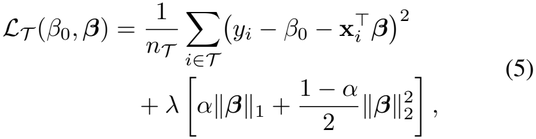

where *β*_0_ is an unpenalised intercept. The parameter *λ >* 0 controls the overall penalty, and *α* ∈ [0, 1] sets the balance between the lasso (*l*_1_) and ridge (squared *l*_2_) terms [41].

All features were z-scored using means and standard deviations computed from the training partition within each cross-validation fold. Hyperparameters (*α, λ*) were selected by subject-wise cross-validation to prevent information leakage across participants.

We calculated mean absolute error (MAE) as the average absolute difference between the model estimates and the recorded clinician ratings. MAE is expressed in points on the 0-3 muscle-tightness scale. For each muscle, we also report the standard deviation of the absolute errors and the coefficient of determination (*R*^2^). For ordinal agreement, we rounded the estimates to the nearest category on the 0-3 scale and calculated exact agreement and quadratic-weighted *κ* [42].

Calibration was examined by regressing observed ratings on predictions. The slopes near unity and small intercepts indicate well-calibrated estimates. Non-zero coefficients in *β* identify which sEMG features contribute most to higher or lower clinical fatigue scores, providing a physiologically interpretable mapping from selected sEMG features to a clinician-anchored, time-resolved measure of fatigue. This procedure supports muscle-specific monitoring and trend analysis that complement conventional, intermittent clinical evaluations.

To establish an interpretable model in clinical practice, a linear mixed-effects model (LMM) was employed to evaluate inter-individual variability and temporal trends. Clinicians were included as a fixed effect in every model so that differences in rating calibration between the two clinicians were not attributed to the sEMG features. By incorporating subject-specific random intercepts, the LMM captured variability across individuals. This approach allowed the model to assess the significance of each feature in predicting *continuous CF assessment* outcomes and to determine how well these features explained variability in muscle fatigue assessment.

The baseline model was

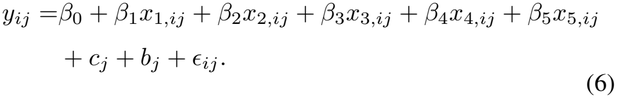

where the *y*_*ij*_ is the outcome variable for observation in observation *i* in subject *j, β*_0_ is a fixed intercept, *β*_1_*−β*_5_ are fixed-effect coefficients for the five sEMG features. In addition, the *x*_1*ij*_*−x*_5*ij*_ are predictor features for observation *i* in subject j, *c*_*j*_ identifies the clinician who assessed participant *j, b*_*j*_ is a random effect for subject *j*, accounting for subject-specific variability, and *ϵ*_*ij*_ is a residual error term for observation *i* in subject *j*.

Throughout the measurement period, the assessment varies not only linearly with time but also nonlinearly. Since fatigue typically evolves gradually during sustained muscle use, we extended the model to include explicit temporal terms and feature-time interactions.

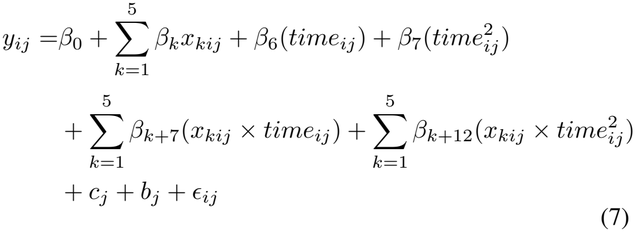

A linear time term *time* captures the monotonic trend, and a quadratic term *time*^2^ accommodates curvature in the trajectory. To allow the association between electrophysiological features and palpation scores to change over a session, each feature was interacted with *time* and *time*^2^.

We used the fixed-effect predictions for the plotted trajectories. For each muscle, we reported mean squared error (MSE), MAE, the standard deviation of the absolute errors, and *R*^2^ from these predictions on the fitting data.

In clinical practice, the minimal clinically important difference (MCID) metric is a criterion that evaluates the smallest difference in observed changes in the distributed observations [43]. It represents the smallest difference in score on the measure or domain of interest that patients or clinicians perceive as beneficial or as a meaningful decline. The MCID was computed for each muscle, and if the MAE is smaller than the MCID, the model’s error is clinically acceptable. The equation for calculating MCID is shown below:

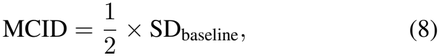

where the SD_baseline_ is the standard deviation of the clinician ratings at baseline.

## III. Results

### A. Quantify Associations Between Subjective Assessments

One clinician assessed 30 participants and the other assessed 10. For each of the nine muscles, we calculated the percentage of participants in each group for whom the clinician selected that muscle as one of the three tightest after the task.

We compared the recorded outcomes between the two clinicians and cohort groups. For the 40 post-task selection profiles, 30 participants were assessed by clinician # 1 and 10 by clinician #2. Muscles that were selected more often in one group also tended to be selected more often in the other (Spearman’s *ρ* = 0.851, 95% CI 0.664–0.970). The overall comparison yielded *p* = 0.228 from the permutation test, and none of the nine individual muscle comparisons was statistically significant ( Fisher’s exact tests, all Holm-adjusted *p ≥* 0.925). These results describe how often each muscle was selected across the two groups. Assessing inter-rater agreement would require both clinicians to assess the same participants. The post-task SF and CF top-three lists shared a mean of 1.15 muscles per participant. The most frequently selected SF muscles were AD (32/40), BR (27/40), and BB (20/40). The corresponding CF muscles were UT (32/40), AD (29/40), and MT (20/40). Fig. 3 shows the post-task muscle selections using heatmaps and body maps. The Pearson’s chi-squared tests of homogeneity were conducted separately for Ranks 1-3 to assess whether the distributions of selected muscles differed between SF and CF assessments. This test assumes the independence of observations within each dataset and evaluates how well the sample data aligns with the expected distribution.

**Fig. 3.**
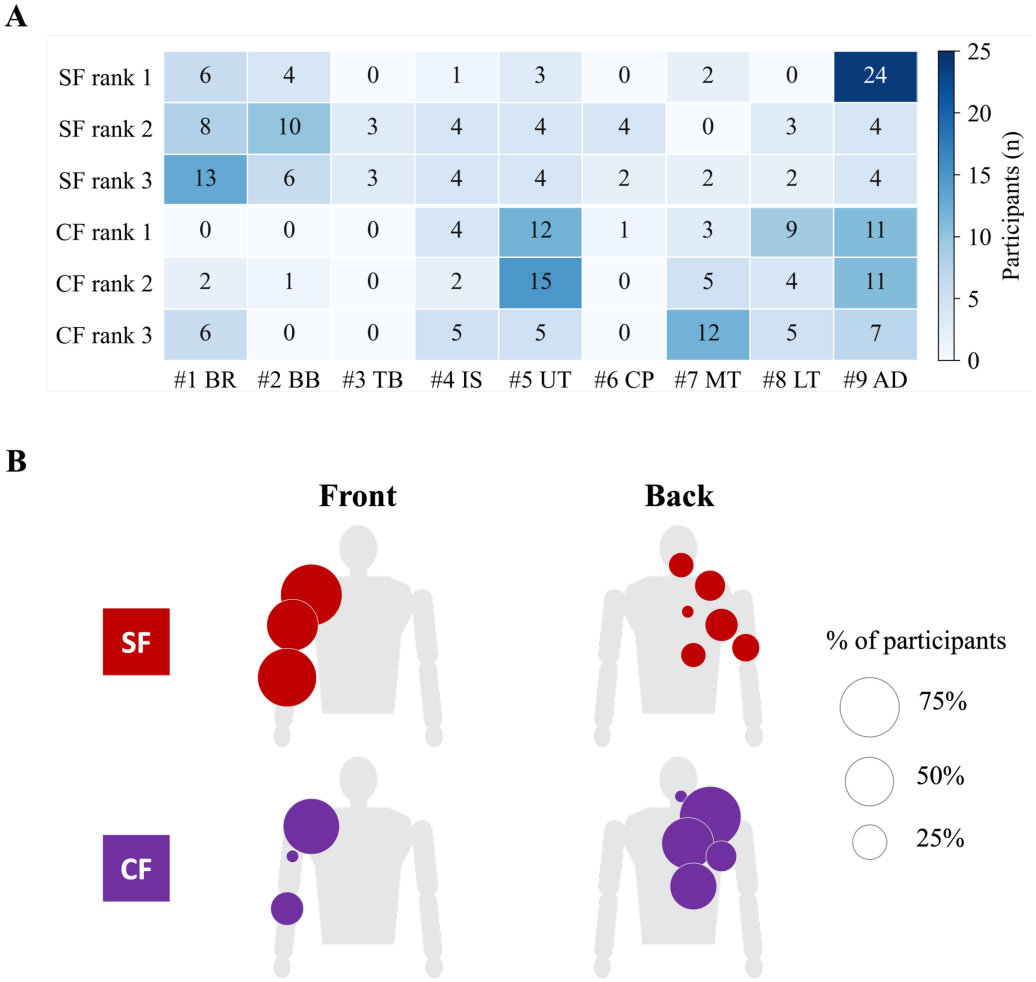
Post-task muscle selections for self-reported fatigue and clinician-assessed muscle tightness assessments. A: Heatmap showing the number of participants for whom each muscle was selected at ranks 1, 2, and 3, separately for SF and CF, B: Body maps showing the percentage of participants for whom each muscle appeared anywhere in the top three, separately for SF and CF. Larger circles indicate higher selection percentages.

To control the error rate across these three rank-wise tests, we applied a Bonferroni adjustment to the per-test significance threshold. After adjustment, the *p*-values were 0.000016, 0.000040, and 0.008072, respectively, indicating statistically significant distributional differences at each rank. For the aggregated top-three selections, analyzed separately, the Pearson chi-squared test of homogeneity gave *p* = 0.000004. These results show that the two assessments are significantly different and do not align in terms of muscle fatigue evaluation. Overall, statistical analysis showed that subjective perception and clinical evaluation capture complementary aspects of muscle fatigue and capture distinct aspects of muscle involvement during fatigue.

### B. Feature Selection

Feature selection was performed to identify the most correlated features to each subjective assessment of muscle fatigue. The RF model was used inside an RFE procedure to identify an outcome-specific subset of the most informative sEMG features. RFE iteratively removed the least important features, yielding improved model stability and interpretability while controlling multicollinearity. The results demonstrated that the best multi-feature set for the SF assessment includes WL, MNF, MDF, MAV and IEMG. On the other hand, for the CF assessment, PF, MNF, DBP, MDF and WL are the selected key sEMG features.

### C. Classification Model Evaluation

Having identified the most outcome-specific subsets of sEMG features, the next step was to establish their relationship with subjective measurements. Since clinical palpation and personal perception show divergence in muscle fatigue, we constructed two separate models from the selected sEMG features for each outcome.

We evaluated muscle fatigue classification using machine learning and deep learning models, such as LR, SVM, KNN and DT. We also expanded the classification framework with considering more advanced classifiers, including CNN, XGBoost, MLP and FT-Transformer. Table I reports AUC-ROC scores by classifier and feature counts for SF and CF. At the five-feature setting, the CNN achieved the highest observed AUC-ROC among the eight classifiers for both outcomes.

**TABLE I.** AUC-ROC of eight classifiers by number of features for predicting top-three inclusion in the SF and CF assessments (evaluation within the 34-participant development cohort)

| **Assessment** | **No. features** | **AUC-ROC** |  |  |  |  |  |  |  |
|  |  | **LR** | **SVM** | **KNN** | **DT** | **CNN** | **XGBoost** | **MLP** | **FT-Transformer** |
|---|---|---|---|---|---|---|---|---|---|
| **SF**<br>(self-reported) | 19 | 0.6680 | 0.4794 | 0.4832 | 0.4352 | 0.6667 | 0.6219 | 0.4907 | 0.6590 |
|  | 15 | 0.6399 | 0.5226 | 0.4856 | 0.4907 | 0.7194 | 0.6034 | 0.5849 | 0.6404 |
|  | 10 | 0.6365 | 0.4479 | 0.4612 | 0.5185 | 0.6797 | 0.5957 | 0.5046 | 0.6003 |
|  | 5 | 0.6283 | 0.5494 | 0.4609 | 0.4907 | **0.7530** | 0.5679 | 0.5494 | 0.6049 |
|  | 1 | 0.3711 | 0.6269 | 0.5271 | 0.4815 | 0.6574 | 0.3958 | 0.5772 | 0.5648 |
| **CF**<br>(clinician-reported) | 19 | 0.7853 | 0.7267 | 0.6406 | 0.5278 | 0.7819 | 0.7932 | 0.8349 | 0.7855 |
|  | 15 | 0.7846 | 0.7284 | 0.6492 | 0.5370 | 0.7599 | 0.8241 | 0.7917 | 0.7438 |
|  | 10 | 0.7929 | 0.7318 | 0.6687 | 0.6296 | 0.7778 | 0.8102 | 0.8071 | 0.7407 |
|  | 5 | 0.7490 | 0.7277 | 0.7428 | 0.6389 | **0.8780** | 0.7307 | 0.7747 | 0.7562 |
|  | 1 | 0.7202 | 0.6029 | 0.6444 | 0.5463 | 0.7709 | 0.6420 | 0.7160 | 0.7145 |

For the CNN model, hyperparameter tuning using grid search was performed to determine the optimal configurations. For the SF assessment, the selected CNN used a batch size of 12, 400 epochs, a learning rate of 0.0001 with the Adam optimizer, a dropout rate of 0.5, 64 filters with a kernel size of 5, and 128 dense units. For the CF assessment, it used a batch size of 20, 100 epochs, a learning rate of 0.0001 with the Adam optimizer, a dropout rate of 0.7, 32 filters with a kernel size of 3, and 256 dense units.

The AUC-ROC values of 0.753 for SF and 0.878 for CF were obtained from an evaluation within the 34-participant development cohort using the optimal hyperparameters and model configurations (Fig. 4A); the corresponding average precision was 0.600 and 0.768 (Fig. 4B). In the separate final evaluation on the six participants held out from model development, the CNN achieved AUC-ROC values of 0.712 for SF and 0.817 for CF. Since these participants came from the same study cohort, this was an internal holdout evaluation. As shown in Fig. 4C, the higher AUC-ROC value for CF indicates that the model reproduced the clinician’s selections more closely in this dataset.

**Fig. 4.**
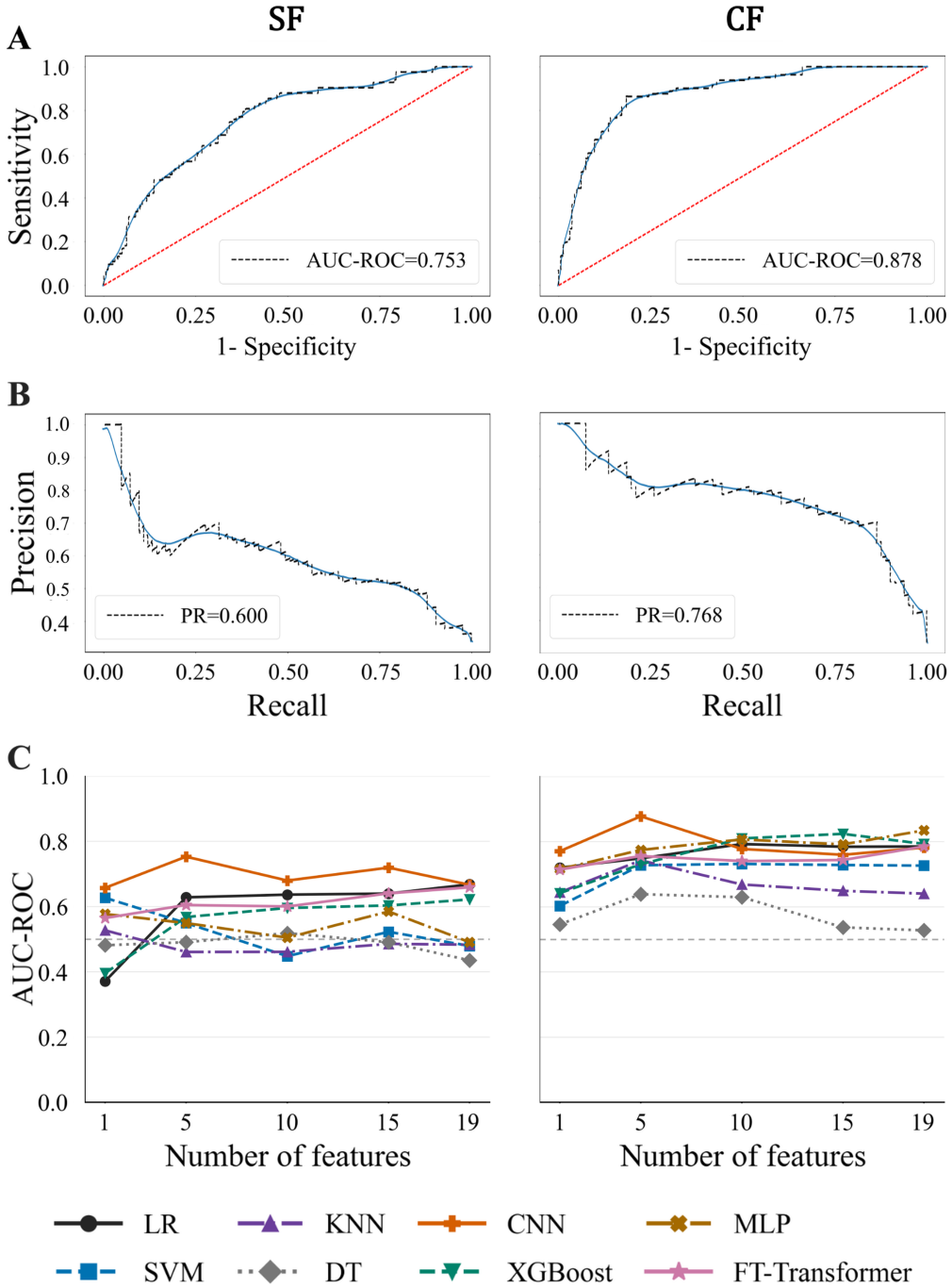
Comparison of model performance of SF and CF assessments evaluation within the 34-participant development cohort. A: Area Under the Receiver Operating Characteristic Curve; B: Average Precision of Precision-Recall; C: 8 classifiers with different numbers of features.

### D. Clinically Interpretable Mapping from sEMG Features to Continuous Assessment

The complexity of machine learning models hinders clinical interpretation, motivating us developing simpler and explainable models supporting decision-making. We first trained an Elastic Net regression to estimate clinician-reported *continuous CF assessment* directly from the five selected sEMG features. Features were standardized, and *α* and *λ* were tuned via nested cross-validation grouped by subject. The Elastic Net’s combined *l*_1_–*l*_2_ penalty yielded a sparse yet stable coefficient profile in the presence of correlated predictors, producing calibrated estimates that tracked clinician ratings.

Performance is summarized by MAE, RMSE, and *R*^2^ metrics, alongside ordinal diagnostics computed from rounded predictions, which support the clinical utility of the mapping. The Elastic Net model achieved an MAE of 0.318, an RMSE of 0.471, and an *R*^2^ of 0.569. Ordinal agreement on the 0–3 scale was strong: exact accuracy = 0.796 and quadratic *κ* = 0.689, indicating substantial agreement and reliable ranking across the continuous CF range, as summarized in Table II. These findings indicate that the mapping preserves clinical ordering while keeping absolute errors within a fraction of a point on the 4-level scale.

**TABLE II.** Overall performance for mapping sEMG features to a clinician-rated continuous fatigue (CF) score on a 0-3 scale.

| **Muscle** | **LMM** |  |  |  |  |  | **Enhanced LMM** |  |  |  |  |  | Δ**(Enhanced LMM – LMM)** |  |
|  | Metrics |  |  |  | Clinical |  | Metrics |  |  |  | Clinical |  | ΔMAE | Δ*R*<sup>2</sup> |
|  | MSE | MAE | STD | *R*<sup>2</sup> | MCID | Rel. | MSE | MAE | STD | *R*<sup>2</sup> | MCID | Rel. |  |  |
|---|---|---|---|---|---|---|---|---|---|---|---|---|---|---|
| #1 (BR) | 0.1656 | 0.3143 | 0.2956 | 0.3406 | 0.2761 | No | 0.1370 | 0.2633 | 0.2606 | 0.4544 | 0.2761 | **Yes** | -0.0510 | +0.1138 |
| #2 (BB) | 0.3523 | 0.3300 | 0.3593 | 0.3057 | 0.3106 | No | 0.1757 | 0.3104 | 0.2822 | 0.6538 | 0.3106 | **Yes** | -0.0196 | +0.3481 |
| #3 (TB) | 0.4997 | 0.4991 | 0.4331 | 0.1933 | 0.3149 | No | 0.4322 | 0.5004 | 0.4272 | 0.3023 | 0.3149 | No | +0.0012 | +0.1090 |
| #4 (IS) | 0.2220 | 0.3364 | 0.3401 | 0.1969 | 0.3528 | **Yes** | 0.2060 | 0.3146 | 0.3278 | 0.2549 | 0.3528 | **Yes** | -0.0218 | +0.0580 |
| #5 (UT) | 0.0534 | 0.1529 | 0.2012 | 0.3443 | 0.2761 | **Yes** | 0.0533 | 0.1148 | 0.2008 | 0.3448 | 0.2761 | **Yes** | -0.0381 | +0.0005 |
| #6 (CP) | 0.4468 | 0.5281 | 0.3594 | 0.1920 | 0.3342 | No | 0.4239 | 0.5408 | 0.3633 | 0.2334 | 0.3342 | No | -0.0233 | +0.0126 |
| #7 (MT) | 0.1938 | 0.2863 | 0.3383 | 0.1454 | 0.3187 | **Yes** | 0.1577 | 0.2649 | 0.2964 | 0.3048 | 0.3187 | **Yes** | -0.0214 | +0.1594 |
| #8 (LT) | 0.2164 | 0.3370 | 0.3427 | 0.1614 | 0.3402 | **Yes** | 0.2106 | 0.3158 | 0.3336 | 0.1841 | 0.3402 | **Yes** | -0.0213 | +0.0228 |
| #9 (AD) | 0.0401 | 0.1119 | 0.1700 | 0.1614 | 0.2338 | **Yes** | 0.0399 | 0.1072 | 0.1690 | 0.2310 | 0.2338 | **Yes** | -0.0047 | +0.0041 |
| **Summary** | 5/9 with MAE ≤ MCID |  |  |  |  |  | **7/9 with MAE ≤ MCID** |  |  |  |  |  |  |  |

Then, the LMM was developed considering generalised population-level effects while accounting for intra-subject correlation. Since a calibration difference could bias the continuous mapping, the LMM was fitted for all participants with clinician as a fixed effect. The baseline LMM specification included the five features as fixed effects and subject-specific random intercepts to account for between-participant variability.

Muscle-wise analyses were performed to assess variation in model fit across the nine muscles (see Fig. 5A). It compares observed clinician-rated muscle tightness with population fixed-effect predictions from the LMM and Enhanced LMM, both adjusted for clinician. Observed tightness increased between 30 and 210 s in all nine muscles, with muscle-specific differences in starting levels and subsequent trajectories.

**Fig. 5.**
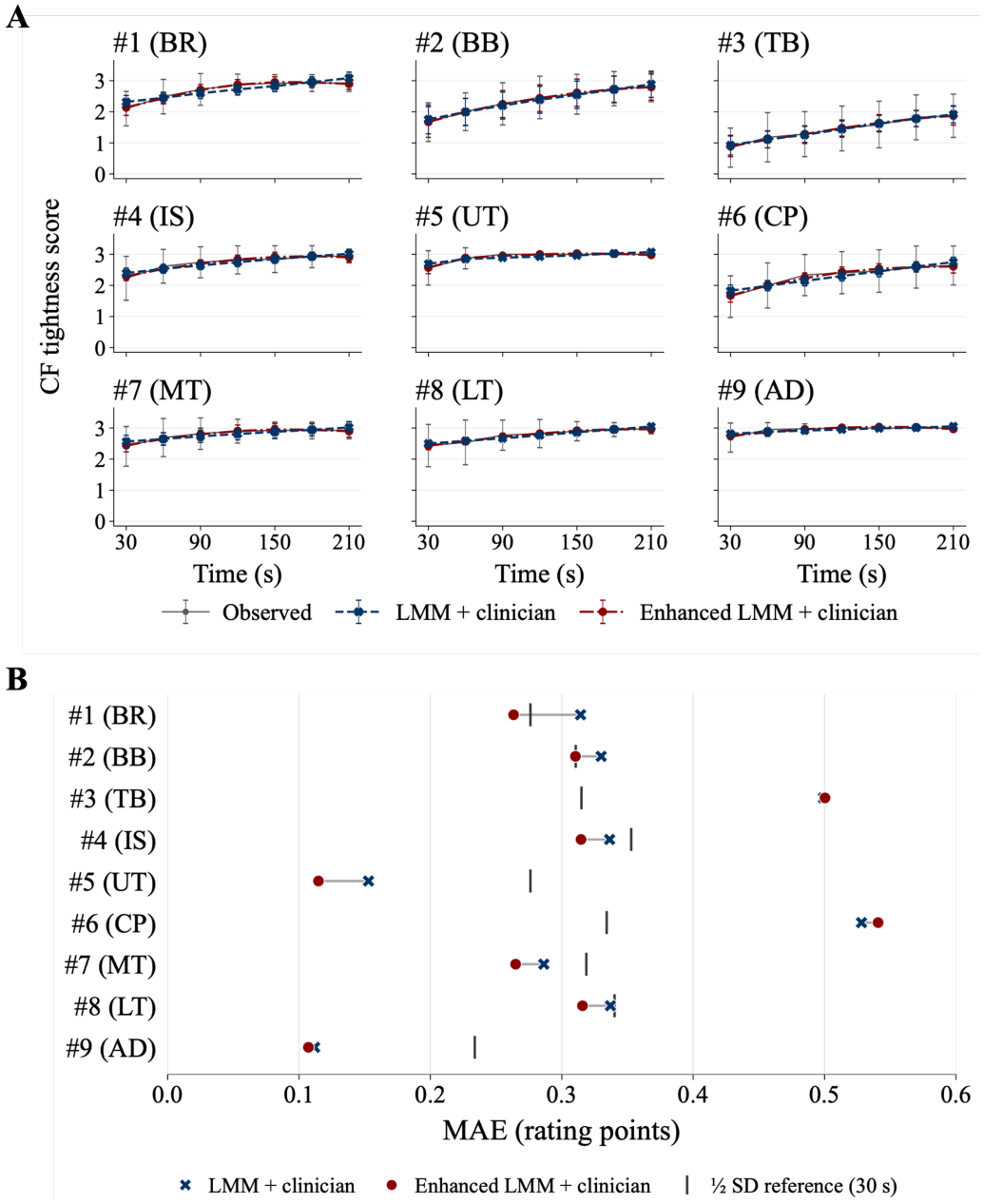
Statistical analysis across nine muscles using linear mixed-effects models. A: baseline and with linear, quadratic time, and interaction terms; B: Mean absolute error per muscle in rating points, compared with one-half of the SD of the 30 s ratings)

Performance was summarized using MAE, with lower values indicating closer agreement between model predictions and observed clinician ratings, illustrated in Fig. 5B. Lower values indicate closer agreement with the recorded ratings. A red circle positioned to the left of its corresponding blue X indicates lower error for the Enhanced LMM. Grey segments connect the two estimates and are not confidence intervals. Black vertical ticks represent half the between-participant sample SD of the raw ratings at 30 s as a reference, which is a minimal clinically important difference.

The clinician-adjusted LMM yielded an overall MAE of 0.3218 rating points (SD of absolute errors, 0.3303) on the 0–3 scale. To capture temporal evolution and potential feature–time dependencies, we evaluated an enhanced LMM by adding linear and quadratic time terms and selected feature-time interaction terms. It improved the overall accuracy and MAE to 0.3036 *±* 0.3346. Consistent with the baseline model, the #9 (AD) muscle yielded the most accurate predictions (MAE = 0.1072 ± 0.1690), which indicates good prediction with low error and variability. The Enhanced LMM reduced MAE in seven of the nine muscles. The largest absolute reductions occurred in brachioradialis, from 0.3143 to 0.2633 points, and upper trapezius, from 0.1529 to 0.1148 points.

Though the enhanced LMM improved the description of average rating trajectories, the reduction in observation-level error was modest and varied across muscles. Not all muscles showed consistent reliability and it varied by muscle group. Because it adds quadratic time and feature–time interactions, this comparison does not isolate the contribution of sEMG features. The results show that muscles #6 (CP) and #3 (TB) in particular exhibit high variability and measurement noise, limiting confidence in their clinical use ( see Fig. 5).

For descriptive context, each muscle’s MAE was compared with one-half of the between-participant standard deviation of the ratings at the first scheduled assessment, 30 s into the task [44]. The enhanced LMM’s MAE was below this reference for seven of the nine muscles (Table III), whereas #6 (CP) and #3 (TB) remained above it. This comparison places the prediction errors alongside the variability in the observed ratings; establishing clinical acceptability and test–retest reliability requires further evaluation.

**TABLE III.** Evaluationof clinician-rated muscle tightness using a linear mixed-effects model (LMM) and an enhanced LMM with time and interaction terms. MSE: Mean Squared Error, MAE: Mean Absolute Error, STD: Standard Deviation, ***R***^**2**^ : Coefficient OF Determination. MCID: Minimal Clinically Important Difference. a muscle is considered reliable if mae ***≤*** mcid.

|  | MAE | RMSE | R<sup>2</sup> | Exact Acc. | Quadratic *κ* |
|---|---|---|---|---|---|
| Overall | 0.318 | 0.471 | 0.569 | 0.796 | 0.689 |

To assess clinical acceptability, the MCID metric [44] was calculated. Based on the MCID and MAE comparison, the predictions using enhanced LMM met the MCID threshold for seven muscles (#1 (BR), #2 (BB), #4 (IS), #5 (UT), #7 (MT), #8 (LT), and #9 (AD)), supporting their use for trend monitoring as shown in Table III. By contrast, #6 (CP) and #3 (TB) did not meet the threshold, indicating the errors varied across muscles.

## IV. Discussion and Future Work

The main contribution of this study is establishing a quantitative framework and examining how engineered sEMG features corresponded to self-reported perceived fatigue and clinician-assessed muscle tightness during the multi-muscle task. Unlike conventional sEMG-based fatigue detection approaches that focus primarily on identifying fatigue-related signal characteristics or predicting a single fatigue-related outcome, this study investigates how electrophysiological features relate to two distinct assessments and to repeated clinician-rated muscle tightness.

The post-task top-three lists shared an average of 1.15 muscles per participant, suggesting that the choice of assessment affects which muscles are prioritised. SF reflects perceived fatigue, whereas CF reflects tightness assessed by palpation. Difficulty localising fatigue to individual muscles and differences in rating criteria may help explain the limited overlap. The sEMG analyses quantify correspondence with these recorded assessments, including repeated clinician ratings of tightness. Independent validation would be needed to establish whether the features track physiological fatigue.

Across participants and muscles, the amplitude features varied widely. For the mean absolute value (MAV), 13% of the variance was attributable to the participant (intraclass correlation coefficient (ICC) 0.13, 95% CI 0.07–0.18) and 41% to the muscle, with similar proportions for the other amplitude features. Most of this variability was specific to the recording site rather than shared across a participant’s muscles. On the other hand, spectral features were considerably more stable (median coefficient of variation of spectral entropy, 5%). Because each participant performed one trial, these results describe variation across participants. Estimating trial-to-trial repeatability would require repeated recordings from the same participants.

The two assessments asked different questions, and the difference between these two subjective measures arises from their distinct physiological interpretations. The SF assessment reflects an internal perception with a physiological focus on metabolic states and perceived muscle effort. Self-reported rankings are affected by localization errors, individual differences in interoceptive sensitivity, and response biases, so the SF label contains error that is unrelated to the physiological state of the muscle.

Importantly, these relationships describe correspondence with the recorded assessments rather than independently validated physiological fatigue states. The study therefore contributes to a better understanding of how subjective assessments and electrophysiological measurements relate during sustained upper-limb activity, providing a foundation for further investigation of muscle-specific fatigue assessment.

### A. Interpretation and Implications of Selected sEMG Features

The study examines correspondence among assessments obtained through different procedures, rather than establishing a single reference standard for muscle fatigue. SF selections reflect perceived fatigue, while CF selections and repeated ratings reflect palpation-based tightness. Differences between these outcomes may arise from the assessment instructions, difficulty localising individual muscles, variation in rating thresholds, or information not captured by sEMG. Such differences do not, on their own, demonstrate distinct latent constructs or establish that one assessment is more valid than another.

An sEMG model fitted to either outcome estimates aspects of the recorded judgement, not an independently measured physiological truth. Sensor-derived features may provide a quantitative description of task-related changes, but they do not arbitrate which subjective report is correct. The contribution is therefore a transparent examination of the relationship between defined outcomes and measured features.

Distinct sets of sEMG features were informative for SF assessment and CF assessment. Features commonly selected for both assessments included MNF, MDF, and WL, highlighting their fundamental roles as fatigue indicators. The prominence of spectral features, such as MNF and MDF, in fatigue assessment is consistent with previous findings that highlight their correlation with muscle fiber conduction velocity and motor unit recruitment patterns [45], [46]. Furthermore, WL, though less frequently emphasised, influenced muscle activation complexity by combining amplitude variations and frequency fluctuations. It is calculated as the sum of differences between consecutive sample values and has previously been identified as an effective feature in previous EMG-based control systems [47].

The difference between these two subjective measures arises from their distinct physiological interpretations. The SF assessment reflects an internal perception with a physiological focus on metabolic states and perceived muscle effort. It was associated with amplitude-based time-domain features. MAV is defined as the integrated sEMG divided by integration time, reflecting the average muscle activation level and correlates with internal sensory feedback during fatigue [48]. The IEMG captures cumulative neural activity intensity during sustained muscle contractions, reflecting progressive recruitment of additional motor units as muscle fibers fatigue [34], [49]. It captures the progressive recruitment of additional motor units required to compensate for declining force in fatigued muscle fibers and is necessary to maintain contraction strength during continuous isometric activity [50]. In contrast, the clinician-based CF assessment emphasizes externally assessed tissue state and mechanical tension and was more strongly linked to spectral features such as PF and DBP. Lower PF values typically accompany slower conduction velocity and increased muscle stiffness, and elevations in DBP are closely matched by clinical assessment of sustained tension and motor unit synchronization patterns detected via palpation.

These findings do not imply that sEMG should replace palpation when a clinician is present. Its potential role is to provide continuous information during a task when no clinician is available, for example at work or during home-based rehabilitation, where the alternative is the person’s own report, and in this cohort, self-report and palpation often selected different muscles. Sensor placement requires anatomical knowledge, but only at the start of a monitoring period, and it can be supported by anatomical landmarks or instrumented garments, whereas palpation requires a trained assessor at every assessment. The fatigue that both assessments missed, or a spectral change without perceptual or palpable consequence, cannot be determined from these data.

### B. Improving Model Generalization and Clinical Applicability

The CNN’s performance at the five-feature setting shows how well it reproduced the recorded top-three selections relative to the other classifiers evaluated under this protocol. Because the convolution operated on ranked, recording-level features, this result gives limited insight into which aspect of the architecture accounted for its performance. The classification targets were derived from post-task assessments. Therefore, evaluating whether a model could support timely alerts or clinical decisions would require prospective testing with inputs available at the time of prediction.

The Elastic Net establishes how well continuous CF assessment can be estimated for new subjects, which deliver robust, multicollinearity-tolerant predictions. The low absolute errors and high accuracy suggest practical utility for tracking per-muscle fatigue trajectories, informing rehabilitation progression, return-to-activity decisions, and ergonomic interventions. The LMM explains why and how strongly sEMG features relate to continuous CF assessment, quantifying population trends and between-muscle variability, evidence that supports physiological interpretation and protocol design. Together, these results indicate that objective electrophysiology can approximate the ordinal clinical scale used in practice, enabling per-muscle and time-resolved assessment.

Muscle-level reliability analyses further refine clinical priorities. Integrating sEMG-based objective features with an interpretable LMM yields muscle-specific, clinically meaningful predictions that align well with continuous CF assessment. Muscles #5 (UT), #7 (MT), #9 (AD), #8 (LT), and #4 (IS) were reliable under both baseline and enhanced models, and #1 (BR) and #2 (BB) became reliable after adding temporal terms. Practically, this prioritizes reliable muscles for continuous monitoring and early-warning applications, whereas #6 (CP) and #3 (TB) muscles may not be suitable targets for predictive intervention strategies until additional data and model refinements are available.

An sEMG model fitted to either outcome estimates aspects of the recorded judgment, not an independently measured physiological truth. These findings do not imply that sEMG should replace palpation when a clinician is present. Sensor-derived features may provide a quantitative description of task-related changes, but they do not arbitrate which subjective report is correct. The contribution is therefore a transparent examination of the relationship between defined outcomes and measured features.

In prospective settings in clinical practice, the classifier could serve as an alert system based on fatigue patterns, with LMM providing the explanatory framework, thereby guiding clinical decisions effectively. Expanding datasets to include diverse populations and various movements and tasks could refine model accuracy and enhance reliability.

### C. Limitations and Future Work

Several limitations of this study should be acknowledged. Owing to dataset constraints, labels and features were linked retrospectively rather than used to prospectively forecast fatigue during the task. While this approach provides a foundation, clinical deployment will require prospective designs that evaluate decision-time performance, alert timing, and user interaction. Additionally, our dataset’s limited size and duration limit its immediate applicability in real-world settings. The current algorithms have primarily been tested and evaluated in offline settings under controlled, low-load isometric contraction tasks. Therefore, prospective studies will be conducted in diverse populations and realistic movements, addressing practical limitations such as data scheduling and report delays. Since our current findings primarily addressed associations under low-load isometric contractions, subsequent studies should extend analyses to dynamic tasks of varying intensities. Sustained isometric holding occurs in occupational activities such as holding a tool in a fixed position during overhead work, and the experimental task captures this sustained holding component. Many occupational tasks, however, also involve cyclic, intermittent, or explosive movements. During dynamic contractions, changes in muscle length and joint angle can affect the recorded sEMG independently of fatigue [51]. Previous studies illustrate that specific muscles may experience fatigue depending on the task performed. Studies highlight the importance of task-specific fatigue assessments in distinct muscle groups. Occupational sheep shearing fatigues lower back muscles prominently [14], tennis predominantly affects the rotator cuff [52], baseball pitching fatigues the infraspinatus muscle more than other upper and lower extremity muscles [53], swimming fatigues shoulder internal rotators heavily [54], and maximal eccentric elbow exercises induce fatigue in biceps brachii, brachioradialis, and brachialis muscles [55].

The same approach could be used to examine how sEMG features relate to muscle-specific self-reports of fatigue and palpation ratings in lower-limb muscles. Weight-bearing tasks place different loading and movement demands on the muscles, so the sEMG features that were informative in our protocol may perform differently in the lower limb.

Additionally, all participants were healthy men who performed a sustained isometric upper-limb task with a fixed 1-kg load. It may have represented different levels of effort relative to individual strength. Because we did not collect a standardized rating of perceived exertion or measure changes in force-generating capacity, the severity of fatigue induced by the task remains unknown. The same absolute load may have represented different levels of relative effort across participants. Sex-related differences in fatigability depend on the muscle group and contraction conditions [56], and variation in subcutaneous tissue thickness can affect recorded sEMG amplitude [57].

The future study requires separate validation in dynamic and intermittent tasks, at different loads, in a sex-balanced cohort, and in other muscle groups and clinical populations. The expansion of the study would significantly strengthen sensor validation and offer comprehensive insights into muscle fatigue under realistic conditions.

Recording conditions remain another source of uncertainty. Although skin preparation and electrode placement followed SENIAM recommendations [27] and an innervation-zone atlas [26], sEMG measurements remain sensitive to electrode position relative to the innervation zone and tendon, inter-electrode distance, skin-electrode impedance, subcutaneous tissue thickness, and crosstalk from neighbouring muscles [28], [58]. The electrodes remained in place during each recording, but the sEMG signal was recorded in a single session for each participant. Therefore, the present data cannot establish between-session repeatability or robustness to electrode reapplication. These properties should be considered in the future when monitoring outside a supervised experiment, where consistent sensor placement may be difficult.

Furthermore, muscles palpated later in the post-task sequence had more time to recover before assessment. Recovery during the sequence may therefore have influenced the clinician’s assessments. Because each muscle was always assessed in the same position in the sequence, the effect of elapsed time could not be separated from differences between muscles.

## V. Conclusion

Muscle fatigue is commonly assessed by subjective reports or palpation by clinicians, with no universally accepted standard. This study developed two complementary tasks to examine how engineered sEMG features correspond to two routinely used approaches for muscle fatigue assessment, participant self-reported fatigue and clinician palpation-based tightness. During the classification task of identifying muscle fatigue statuses, a CNN model achieved an AUC-ROC score of 0.817 for clinician selections and 0.712 for participant selections; For the regression task of evaluating sEMG features related to repeated clinician-rated muscle tightness, an Elastic Net achieved an MAE of 0.318 with substantial ordinal agreement (quadratic *κ* = 0.689). These findings quantify how sEMG features relate to muscle-specific assessments during an isometric contraction task. This study provides a foundation for examining how electrophysiological measurements relate to muscle-specific perceptions and clinician judgments within the task. Further validation across sexes, loads, and movement conditions is needed to be established for generalization.

## Data Availability

All data produced in the present study are available upon reasonable request to the authors.

## Acknowledgment

We thank Liuhua Peng at the University of Melbourne for valuable advice and guidance on the statistical analysis.

