## Supplementary Table 1, Supplementary Table 2 for "A Multimuscle Surface EMG Study Relating Perceived Fatigue and Clinician-Rated Muscle Tightness During Isometric Contraction"

TABLE S1
Demographic characteristics of the study cohort (n=40). Age is reported as the number and percentage of participants in each age group. Anthropometric measures are reported as the mean (sample standard deviation) for the full cohort.

| Characteristic | Cohort summary |
| --- | --- |
| Age group (years) | $n$ (%) |
| 20–29 | 25 (62.5%) |
| 30–45 | 15 (37.5%) |
| Height (m) | 1.76 (0.06) |
| Weight (kg) | 78.5 (11.3) |
| BMI ($kg/m^2$) | 25.3 (3.0) |

TABLE S2
Eight classifiers and input representations

| Model | Representation and output | Development-selected controls |
| --- | --- | --- |
| LR | L2-regularized logistic regression on $\mathbf{d}$ | Inverse penalty strength and class weighting |
| SVM | Linear or radial-basis kernel score on $\mathbf{d}$ | Penalty, kernel and kernel scale; training-only calibration if used |
| KNN | Neighbor class proportion in feature space | Neighbor count, distance metric and uniform/distance weights |
| DT | Recursive feature thresholds | Maximum depth, minimum leaf size and pruning |
| CNN | One channel, sequence length $k$; sigmoid output | 1–3 blocks, 8–64 filters, 16–256 dense units, dropout and training settings |
| XGBoost | Binary-logistic gradient-boosted trees | Tree count/depth, learning rate, sampling and regularization |
| MLP | Fully connected nonlinear layers; sigmoid output | Hidden-layer count/width, dropout and training settings |
| FT-Transformer | Feature-specific scalar tokens, attention and binary head | Token width, attention heads, block count, dropout and training settings |
